# Brazilian clinicians’ perspectives on bacteriophage therapy for bacterial infections: awareness, acceptance, and implementation requirements

**DOI:** 10.64898/2026.12.14.26370421

**Authors:** Carlos Eduardo Mendes de Sousa, Edson Jose da Silva-Junior, Lucas Miguel de Carvalho, Raquel Girardello, Willames M. B. S. Martins

**Affiliations:** Universidade de Cuiabá, Faculdade de Medicina, Mato Grosso, Brazil; Department of Psychiatry, Escola Paulista de Medicina, Universidade Federal de São Paulo, São Paulo, Brazil; Health Sciences Post-Graduate Program, Universidade São Francisco, 218, São Francisco Ave., Bragança Paulista, São Paulo, Brazil; Biology Department, University of Oxford, Oxford, United Kingdom

**Keywords:** Antimicrobial resistance, Clinician awareness, Clinical implementation, Brazil

## Abstract

**Background:** Bacteriophage therapy has gained renewed attention as a potential strategy against antimicrobial-resistant bacterial infections. However, its clinical implementation depends partly on healthcare professionals’ awareness and acceptance.

**Objectives:** To assess Brazilian clinicians’ awareness and perceptions of bacteriophage therapy and identify perceived requirements for its clinical implementation.

**Methods:** A cross-sectional online survey was conducted among Brazilian clinicians between July and August 2024. The questionnaire assessed professional characteristics, awareness, willingness to consider phage therapy, potential clinical indications, and perceived implementation requirements. Associations were evaluated using chi-square or Fisher’s exact tests, as appropriate.

**Results:** Among 319 clinicians from all five geographical regions of Brazil, 167 (52.4%) reported previous awareness of bacteriophage therapy. Awareness was significantly higher among infectious disease specialists than among clinicians from other specialties (96.0% vs 44.2%; P < 0.001). Among previously aware respondents, 166/167 (99.4%) expressed willingness to consider bacteriophage therapy when clinically indicated. The most frequently identified potential indications were diabetic foot infections (51.5%), skin infections (39.5%), and prosthetic and orthopaedic device infections (26.3%). Within this subgroup, additional clinical evidence (76.0%), financial investment (38.3%), and phage-production infrastructure (30.5%) were the leading perceived implementation requirements.

**Conclusions:** Awareness of bacteriophage therapy varied across medical specialties and professional backgrounds. Despite high willingness to consider its clinical use among previously aware respondents, important scientific and organisational requirements were identified. These findings may inform professional education, research priorities, and discussions on the potential integration of phage therapy into healthcare in Brazil.

## 1. Introduction

Antimicrobial resistance (AMR) is a major global public health challenge, threatening the effective treatment of bacterial infections and increasing the burden on healthcare systems [1,2]. The increasing burden of AMR, particularly in healthcare settings, has intensified interest in alternative and complementary therapeutic strategies [3,4]. Among these, bacteriophage (phage) therapy has gained renewed attention because of its potential activity against antibiotic-resistant bacteria [5].

Despite increasing scientific interest, the integration of phage therapy into routine clinical practice remains limited. Important challenges include limited evidence from randomised clinical trials, the absence of established regulatory and clinical guidelines, and limited awareness among healthcare professionals [6]. Phages offer several potential advantages, including high specificity towards target pathogens, limited disruption of the normal microbiota, and activity against antibiotic-resistant bacteria [7]. However, translating these characteristics into clinical applications requires not only further scientific evidence but also appropriate healthcare infrastructure, professional expertise, and regulatory frameworks.

In Brazil, antimicrobial resistance represents an important challenge for healthcare delivery, yet clinical and translational research on phage therapy remains limited [7,8]. Although the country has a history of therapeutic bacteriophage use dating back to the 1920s and 1930s [9], contemporary evidence regarding Brazilian clinicians’ familiarity with this approach is scarce. Understanding clinicians’ perspectives is particularly relevant because their awareness, acceptance, and perceived needs may influence future professional education, research priorities, and discussions concerning the clinical implementation of phage therapy.

This study aimed to assess awareness and perceptions of bacteriophage therapy among Brazilian clinicians, investigate their willingness to consider its clinical use, and identify perceived requirements for its future implementation in Brazil.

## 2. Materials and methods

### 2.1 Ethical considerations

The study was approved by the Research Ethics Committee of Universidade São Francisco (Process No. 6.994.666) and conducted in accordance with the Brazilian General Data Protection Law (Lei Geral de Proteção de Dados, LGPD).

All participants provided written informed consent before inclusion and agreed to the publication of their data in scientific media. All collected data were anonymised to protect participant confidentiality.

In accordance with Circular Letter No. 2/2021/CONEP/SECNS/MS, which provides guidance for research conducted in virtual environments, study data were securely stored in spreadsheet format on Google Drive and were accessible only to the responsible researchers, as approved by the Research Ethics Committee.

### 2.2 Study design and participants

A cross-sectional analytical study was conducted among Brazilian clinicians between July and August 2024 using a structured online questionnaire. Participants were recruited through a non-probability, voluntary-response sampling approach. The questionnaire was distributed via social media platforms and professional networks, targeting clinicians working in healthcare services across Brazil.

### 2.3 Questionnaire development and data collection

A structured questionnaire was developed specifically for this study to assess clinicians’ perceptions of antimicrobial resistance and bacteriophage therapy. Before dissemination, the questionnaire was reviewed by clinicians to evaluate the clarity and relevance of its questions, and their feedback was incorporated into the final version.

The questionnaire was administered through Google Forms and collected sociodemographic and professional information, including sex, age group, geographical region of practice, years of medical experience, medical specialty, academic qualification, and type of healthcare service. Additional questions assessed perceptions of the current management of bacterial infections, factors compromising therapeutic success, previous awareness of bacteriophage therapy, acceptance of alternative antimicrobial strategies, willingness to consider bacteriophage therapy in clinical practice, potential clinical indications, and perceived requirements for its future implementation in Brazil.

Multiple-response questions were used to assess medical specialties, potential clinical indications, and implementation requirements; therefore, cumulative percentages could exceed 100%. Participants were also asked to rate the potential contribution of bacteriophage therapy to combating antimicrobial resistance using a scale from 0 to 10.

Questions concerning potential clinical indications, willingness to use bacteriophage therapy, and perceived implementation requirements were restricted to respondents who reported previous awareness of bacteriophage therapy. The complete questionnaire, including the original Portuguese version and its English translation, is provided in Supplementary Material S1.

### 2.4 Statistical Analysis

Statistical analyses were performed using R statistical software (v.4.4.0). Descriptive statistics were used to characterise the study population and summarise questionnaire responses. Categorical variables were expressed as absolute frequencies and percentages.

Associations between previous awareness of bacteriophage therapy and demographic or professional characteristics were evaluated using Pearson’s chi-square test or Fisher’s exact test, as appropriate. The variables examined included medical specialty, years of professional experience, academic qualification, and type of healthcare service.

For statistically significant chi-square associations, post-hoc analyses were performed using adjusted standardised residuals to identify categories contributing to the observed differences. Absolute adjusted residuals greater than 1.96 were considered indicative of categories contributing to the association, with positive residuals indicating observed frequencies higher than expected under the null hypothesis. Statistical significance was established at P < 0.05.

## 3. Results

A total of 319 clinicians from all five geographical regions of Brazil participated in the survey (Figure S1). Most respondents were female (55.8%), aged 31–40 years (29.8%) and had 2–5 years of professional experience (36.4%). Most worked in both public and private healthcare sectors (80.3%) and had completed medical residency training (70.8%) (Table 1). Infectious diseases (16.6%), internal medicine (10.7%), and anaesthesiology (6.0%) were the most frequently reported medical specialties (Table 2).

**Table 1.** Demographic and professional characteristics of Brazilian clinicians included in the survey (n=319)

| Variable | n (%) |
|---|---|
| **Sex** |  |
| Female | 178 (55.8) |
| Male | 141 (44.2) |
| **Age group** |  |
| 20–30 years | 60 (18.8) |
| 31–40 years | 95 (29.8) |
| 41–50 years | 72 (22.6) |
| 51–60 years | 60 (18.8) |
| 61–70 years | 20 (6.3) |
| 71–80 years | 8 (2.5) |
| ≥81 years | 4 (1.3) |
| **Years practicing medicine** |  |
| 0–2 years | 36 (11.3) |
| >2–5 years | 116 (36.4) |
| >5–10 years | 99 (31.0) |
| >10 years | 68 (21.3) |
| **Highest academic/professional qualification** |  |
| Medical residency | 226 (70.8) |
| Master’s degree | 30 (9.4) |
| Undergraduate degree only | 22 (6.9) |
| Specialist training courses | 17 (5.3) |
| Postdoctoral training | 14 (4.4) |
| Doctoral degree (PhD) | 10 (3.1) |
| **Type of healthcare service** |  |
| Public and private sectors | 256 (80.3) |
| Public only | 33 (10.3) |
| Private only | 30 (9.4) |

**Table 2.**
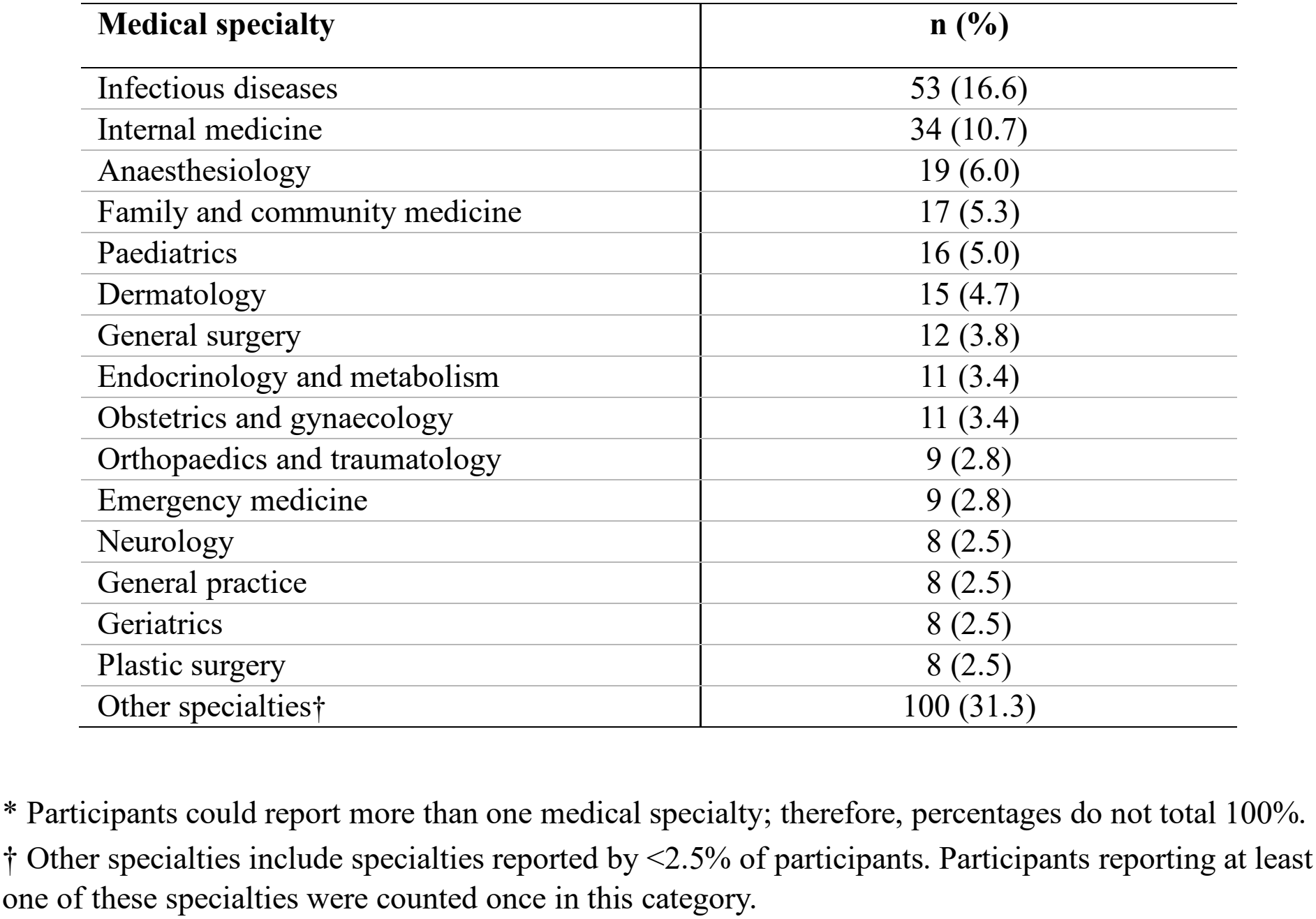
Medical specialties reported by participating clinicians (n = 319)*.

Previous awareness of bacteriophage therapy was reported by 167/319 clinicians (52.4%). Awareness was significantly associated with medical specialty, professional experience, academic qualification, and healthcare setting. Infectious diseases specialists reported substantially greater awareness than clinicians from other specialties (51/53 [96.2%] vs 116/266 [43.6%]; P < 0.001; standardised residual = 6.4). Professional experience was also associated with awareness (P = 0.007), particularly among clinicians with more than 10 years of practice (standardised residual = 2.6). Similarly, academic qualification was significantly associated with awareness (P = 0.002), with PhD-qualified respondents showing a particularly strong association (adjusted standardised residual = 3.3). Clinicians working in both public and private healthcare sectors also demonstrated greater awareness than those working exclusively in one sector (P = 0.018).

Among clinicians previously aware of bacteriophage therapy (n = 167), 46.1% rated the current management of bacterial infections as moderate and 44.3% as good, whereas 6.6% and 2.4% rated it as poor and very poor, respectively. Bacterial resistance was the most frequently identified factor perceived to compromise therapeutic success (Table S1).

Within this subgroup, 166/167 (99.4%) expressed willingness to consider bacteriophage therapy when clinically indicated. The most frequently identified potential clinical indications were diabetic foot infections (51.5%), skin infections (39.5%), prosthetic and orthopaedic device infections (26.3%), and biofilm-associated infections (24.0%) (Figure 1A). Infectious diseases specialists were significantly more likely than clinicians from other specialties to recognise the potential application of bacteriophage therapy in biofilm-associated infections, prosthetic and orthopaedic device infections, skin infections, diabetic foot infections, and multidrug-resistant microorganism decolonisation (P ≤ 0.002; standardised residuals = 3.1– 4.6).

**Figure 1.**
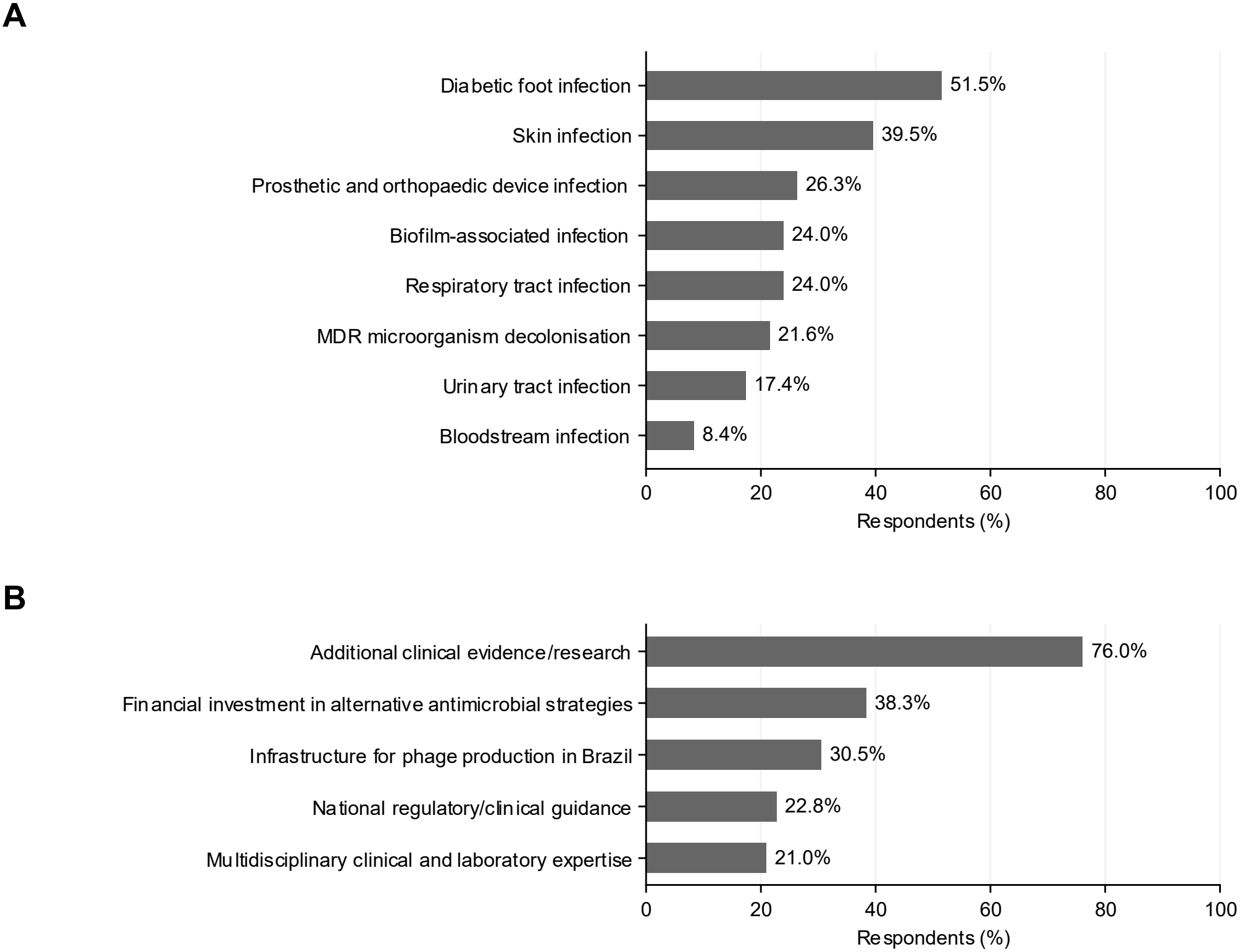
Clinicians’ perceptions of potential clinical applications and requirements for the implementation of bacteriophage therapy in Brazil. (A) Clinical conditions considered potential indications for bacteriophage therapy. (B) Factors considered essential for the future implementation of bacteriophage therapy in Brazil. Analyses were restricted to clinicians who reported previous awareness of bacteriophage therapy (n = 167). Respondents could select more than one option; therefore, percentages do not total 100%. Values are presented as the percentage of respondents selecting each option.

Regarding the perceived requirements for implementing bacteriophage therapy in Brazil, additional clinical evidence was the most frequently selected factor (76.0%), followed by financial investment in alternative antimicrobial strategies (38.3%), infrastructure for bacteriophage production (30.5%), national regulatory guidance (22.8%), and multidisciplinary teams with clinical and laboratory expertise in phage therapy (21.0%) (Figure 1B). Respondents also rated the potential contribution of bacteriophage therapy to combating antimicrobial resistance highly, with a median score of 9/10 and a mean score of 8.7 ± 1.6; most responses were between 8 and 10.

## 4. Discussion

This study provides insight into Brazilian clinicians’ awareness and perceptions of bacteriophage therapy and identifies perceived requirements for its future clinical implementation. Previous awareness was reported by 52.4% of respondents, a proportion comparable to those reported in the USA (49%) and the UK (58.8%) [10,11]. In Australia, infectious diseases and clinical microbiology specialists and trainees reported moderate self-assessed knowledge, with a median score of 3 on a five-point Likert scale [12]. Although differences in study populations, recruitment strategies, and assessment methods limit direct comparisons, these findings illustrate the variability in clinicians’ familiarity with phage therapy across healthcare settings and highlight the relevance of investigating professional awareness in different national healthcare contexts.

Within our cohort, awareness differed significantly according to medical specialty, professional experience, academic qualification and healthcare setting. Infectious diseases specialists demonstrated substantially greater awareness than clinicians from other specialties, potentially reflecting greater exposure to antimicrobial resistance, complex infections and emerging therapeutic strategies. Greater awareness among clinicians with longer professional experience and higher academic qualifications may similarly reflect differences in clinical and research exposure. However, these explanations remain speculative because the study did not directly assess professional exposure to phage therapy or multidrug-resistant infections. These differences suggest that professional educational needs may vary across medical specialties and career stages, an important consideration when developing future educational initiatives concerning alternative antimicrobial therapies

Beyond awareness, almost all previously aware respondents expressed willingness to consider bacteriophage therapy when clinically indicated (99.4%). This finding indicates substantial receptiveness within this subgroup, although intended use should not be interpreted as evidence of actual prescribing behaviour or willingness among Brazilian clinicians generally. Respondents identified several potential clinical applications, particularly diabetic foot infections, skin infections, prosthetic and orthopaedic device infections, and biofilm-associated infections. Infectious diseases specialists were more likely than other clinicians to recognise the potential application of phage therapy across several clinical scenarios, which may reflect their experience managing complex bacterial infections. These findings broadly align with an international clinician survey identifying bone and joint, respiratory and urinary tract infections as priority syndromes for phage therapy [13], as well as the broader therapeutic interest in phages for chronic and persistent bacterial infections [14]. From a public health perspective, these findings provide preliminary information on clinical areas in which professional interest in phage therapy may be concentrated, although they do not establish clinical effectiveness or priorities for its adoption.

Despite this willingness to consider phage therapy, respondents identified several requirements for its future implementation in Brazil. Additional clinical evidence was the most frequently identified requirement for future implementation, alongside investment, phage-production infrastructure, regulatory guidance and multidisciplinary expertise. This indicates that favourable perceptions alone may be insufficient for clinical adoption, with respondents also recognising scientific, organisational and regulatory requirements. Similar challenges have been reported internationally, including regulatory uncertainty, access to suitable phage preparations and the need for standardised clinical and production procedures [10–12,15]. Although our findings do not establish the readiness of the Brazilian healthcare system, they identify priorities perceived by clinicians that may inform future implementation discussions. In the context of antimicrobial resistance, these perceptions may help inform discussions on research investment, professional training and the development of institutional capacity for evaluating emerging antimicrobial strategies. Future studies involving other healthcare professionals and assessments of institutional capacity could provide a broader understanding of the requirements for phage therapy implementation in Brazil.

Several limitations should be considered when interpreting our findings. The online recruitment strategy, based on social media and professional networks, may have introduced selection and self-selection bias, potentially favouring clinicians with a greater interest in antimicrobial resistance or alternative therapies. In addition, although the questionnaire was reviewed by clinicians before dissemination, it was developed specifically for this study and did not undergo formal psychometric validation. The sample was not designed to be representative of the Brazilian medical workforce, and the uneven distribution of medical specialties further limits the generalisability of the findings. Importantly, several phage-specific questions were restricted to the 167 respondents with previous awareness of phage therapy; therefore, the high willingness to consider its clinical use within this subgroup cannot be extrapolated to Brazilian clinicians more broadly. Furthermore, because the questionnaire was disseminated through social media and professional networks, the total number of clinicians reached could not be determined, precluding calculation of a response rate. Finally, responses reflected self-reported perceptions and intended behaviour rather than actual clinical practice. Nevertheless, the inclusion of clinicians from all five geographical regions provides an initial geographically broad perspective on awareness and perceptions of phage therapy in Brazil.

This exploratory survey identified differences in awareness of bacteriophage therapy across medical specialties and professional backgrounds among Brazilian clinicians. Although willingness to consider its clinical use was substantial among previously aware respondents, participants identified additional clinical evidence, investment, production infrastructure, and regulatory guidance as important requirements for future implementation. These findings may inform targeted professional education, future research priorities, and public health discussions concerning the potential role of bacteriophage therapy as an alternative or complementary strategy against antimicrobial-resistant bacterial infections in Brazil.

## Data Availability

All data produced in the present study are available upon reasonable request to the authors

## CRediT authorship contribution statement

**Conceptualization:** C.E.M.S., W.M.B.S.M.

**Methodology:** C.E.M.S., E.J.S.J.

**Formal analysis:** C.E.M.S., E.J.S.J., L.M.C.

**Resources:** R.G., W.M.B.S.M.

**Writing – original draft:** W.M.B.S.M.

**Writing – review & editing:** C.E.M.S., E.J.S.J., L.M.C., R.G., W.M.B.S.M.

All authors contributed extensively to the work presented in this paper. All authors discussed the results and implications and commented on the manuscript at all stages.

## Data Availability Statement

The anonymised data underlying this article are available from the corresponding author upon reasonable request.

## Transparency declarations

All authors report no potential conflicts of interest.

## Declaration of generative AI and AI-assisted technologies in the manuscript preparation process

During preparation of this manuscript, the authors used ChatGPT (OpenAI) to assist with language editing, presentation and organisation of manuscript content, and refinement of tables and figures. All AI-assisted outputs were critically reviewed and verified by the authors against the original data and relevant sources. The authors made the final decisions regarding all analyses, interpretations and manuscript content and take full responsibility for the published work.

## Acknowledgements

We thank all healthcare professionals who supported the dissemination of the survey within their professional networks and workplaces, and all clinicians who participated in the study for their time and valuable contributions.

