## Supplemental Material 1 for "Brazilian clinicians’ perspectives on bacteriophage therapy for bacterial infections: awareness, acceptance, and implementation requirements"

**Project: Medical perceptions of bacteriophage use in Brazil**

**Supervisor: Dr. Willames Martins**

**Student: Carlos Eduardo de Sousa**

**Questionnaire**

**Sociodemographic data**

**1. Sex**

□ Male	□ Female	□ Non-binary

**2. Age group**

□ 20 - 30	□ 31 - 40	□ 41 - 50	□ 51 - 60	□ 61 - 70	□ 71 - 80	□ 80 or older

**3. Location of practice**

□ Acre (AC)

□ Alagoas (AL)

□ Amapá (AP)

□ Amazonas (AM)

□ Bahia (BA)

□ Ceará (CE)

□ Distrito Federal (DF)

□ Espírito Santo (ES)

□ Goiás (GO)

□ Maranhão (MA)

□ Mato Grosso (MT)

□ Mato Grosso do Sul (MS)

□ Minas Gerais (MG)

□ Pará (PA)

□ Paraíba (PB)

□ Paraná (PR)

□ Pernambuco (PE)

□ Piauí (PI)

□ Rio de Janeiro (RJ)

□ Rio Grande do Norte (RN)

□ Rio Grande do Sul (RS)

□ Rondônia (RO)

□ Roraima (RR)

□ Santa Catarina (SC)

□ São Paulo (SP)

□ Sergipe (SE)

□ Tocantins (TO)

**Education and professional background**

**4. Number of years practising medicine (from graduation)**

□ 0 - 2 years

□ 2 - 5 years

□ 5 - 10 years

□ More than 10 years

**5. Specialty (More than one response allowed)**

□ Acupuncture

□ Allergy and immunology

□ Anaesthesiology

□ Angiology

□ Cardiology

□ Cardiovascular surgery

□ Hand surgery

□ Head and neck surgery

□ Digestive system surgery

□ General surgery

□ Surgical oncology

□ Paediatric surgery

□ Plastic surgery

□ Thoracic surgery

□ Vascular surgery

□ Internal medicine

□ Coloproctology

□ Dermatology

□ Endocrinology and metabolism

□ Endoscopy

□ Gastroenterology

□ Medical genetics

□ Geriatrics

□ Obstetrics and gynaecology

□ Haematology and haemotherapy

□ Homeopathy

□ Infectious diseases

□ Mastology

□ Emergency medicine

□ Family and community medicine

□ Occupational medicine

□ Traffic medicine

□ Sports medicine

□ Physical medicine and rehabilitation

□ Intensive care medicine

□ Forensic medicine and medical expertise

□ Nuclear medicine

□ Preventive and social medicine

□ Nephrology

□ Neurosurgery

□ Neurology

□ Clinical nutrition

□ Ophthalmology

□ Clinical oncology

□ Orthopaedics and traumatology

□ Otorhinolaryngology

□ Pathology

□ Clinical pathology/laboratory medicine

□ Paediatrics

□ Pulmonology

□ Psychiatry

□ Radiology and diagnostic imaging

□ Radiotherapy

□ Rheumatology

□ Urology

**6. Level of qualification**

□ Undergraduate medical degree

□ Specialisation (Residency)

□ Master's degree

□ Doctorate (PhD)

□ Postdoctoral training

**7. Type of healthcare service (public or private)**

□ Public

□ Private

□ Both

**Specific information**

**8. How would you rate the current situation regarding the treatment of bacterial infections?**

□ Very good

□ Good

□ Moderate

□ Poor

□ Very poor

**9. Which factors most compromise the treatment of bacterial infections?**

□ Bacterial resistance

□ Limited therapeutic options (unavailability of drugs in healthcare facilities)

□ Prolonged treatment

□ Scarcity of new drugs

□ Other:

**10. Have you previously heard of bacteriophage therapy for the treatment of bacterial infections?**

□ YES	□ NO

**11. Based on your clinical experience, would alternatives to antibiotics be important?**

□ YES	□ NO

**12. If clinically indicated, would you use bacteriophages to treat bacterial infections?**

□ YES	□ NO

**13. In your opinion, in which of the following clinical situations could bacteriophages be considered a therapeutic option? (More than one response allowed)**

□ Prosthetic and orthopaedic device infections

□ Infections caused by biofilm-forming microorganisms

□ Bloodstream infection

□ Urinary tract infection

□ Skin infection

□ Decolonisation of multidrug-resistant microorganisms

□ Diabetic foot infection

□ All

□ None of these

□ Other: Please specify

**14. In your opinion, what would be essential for bacteriophage use to be implemented in healthcare institutions in Brazil?**

□ More evidence from clinical studies/research

□ Recommendations from the Brazilian Ministry of Health through official documents (guidelines, manuals)

□ Infrastructure for the production of bacteriophage-based products in Brazil

□ Financial investment to establish new therapies for the treatment of infections in Brazil

□ Multidisciplinary teams with clinical and laboratory expertise in the proposed field

**15. On a scale from 0 to 10, how much do you think approaches such as bacteriophage use could contribute to combating antimicrobial resistance?**

□ 1

□ 2

□ 3

□ 4

□ 5

□ 6

□ 7

□ 8

□ 9

□ 10

**Projeto: Percepção médica ao uso de bacteriófagos no Brasil**

**Orientador: Dr. Willames Martins**

**Aluno: Carlos Eduardo de Sousa**

**Questionário**

**Dados sociodemográficos**

1. **Sexo**

☐ Masculino ☐ Feminino ☐ Não Binário

2. **Faixa etária**

☐ 20 - 30 ☐ 31 - 40 ☐ 41- 50 ☐ 51 - 60 ☐ 61 - 70 ☐ 71 - 80 ☐ 80 ou mais

3. **Local de atuação**

☐ Acre (AC)

☐ Alagoas (AL)

☐ Amapá (AP)

☐ Amazonas (AM)

☐ Bahia (BA)

☐ Ceará (CE)

☐ Distrito Federal (DF)

☐ Espírito Santo (ES)

☐ Goiás (GO)

☐ Maranhão (MA)

☐ Mato Grosso (MT)

☐ Mato Grosso do Sul (MS)

☐ Minas Gerais (MG)

☐ Pará (PA)

☐ Paraíba (PB)

☐ Paraná (PR)

☐ Pernambuco (PE)

☐ Piauí (PI)

☐ Rio de Janeiro (RJ)

☐ Rio Grande do Norte (RN)

☐ Rio Grande do Sul (RS)

☐ Rondônia (RO)

☐ Roraima (RR)

☐ Santa Catarina (SC)

☐ São Paulo (SP)

☐ Sergipe (SE)

☐ Tocantins (TO)

**Dados de formação**

4. **Quantidade de anos exercendo a medicina (a contar depois da graduação)**

☐ 0 - 2 anos

☐ 2 - 5 anos

☐ 5 - 10 anos

☐ Mais de 10 anos

5. **Especialidade (Aceita mais de 1 resposta)**

☐ Acupuntura

☐ Alergia e imunologia

☐ Anestesiologia

☐ Angiologia

☐ Cardiologia

☐ Cirurgia cardiovascular

☐ Cirurgia da mão

☐ Cirurgia de cabeça e pescoço

☐ Cirurgia do aparelho digestivo

☐ Cirurgia geral

☐ Cirurgia oncológica

☐ Cirurgia pediátrica

☐ Cirurgia plástica

☐ Cirurgia torácica

☐ Cirurgia vascular

☐ Clínica médica

☐ Coloproctologia

☐ Dermatologia

☐ Endocrinologia e metabologia

☐ Endoscopia

☐ Gastroenterologia

☐ Genética médica

☐ Geriatria

☐ Ginecologia e obstetrícia

☐ Hematologia e hemoterapia

☐ Homeopatia

☐ Infectologia

☐ Mastologia

☐ Medicina de emergência

☐ Medicina de família e comunidade

☐ Medicina do trabalho

☐ Medicina do tráfego

☐ Medicina esportiva

☐ Medicina física e reabilitação

☐ Medicina intensiva

☐ Medicina legal e perícia médica

☐ Medicina nuclear

☐ Medicina preventiva e social

☐ Nefrologia

☐ Neurocirurgia

☐ Neurologia

☐ Nutrologia

☐ Oftalmologia

☐ Oncologia clínica

☐ Ortopedia e traumatologia

☐ Otorrinolaringologia

☐ Patologia

☐ Patologia clínica/medicina laboratorial

☐ Pediatria

☐ Pneumologia

☐ Psiquiatria

☐ Radiologia e diagnóstico por imagem

☐ Radioterapia

☐ Reumatologia

☐ Urologia

6. **Grau de formação**

☐ Graduação

☐ Especialização (Residência)

☐ Mestrado

☐Doutorado

☐Pós-Doutorado

7. **Tipo de serviço que trabalha (Público ou privado)**

☐ Público

☐ Privado

☐ Ambos

**Informações Especificas**

8. **Como se encontra o atual cenário no tratamento de infecções bacterianas?**

☐ Muito bom

☐ Bom

☐ Moderado

☐ Ruim

☐ Muito ruim

9. **Qual o fator de maior comprometimento no tratamento de infecções bacterianas?**

☐ Resistência bacteriana

☐ Limitação de opções terapêuticas (indisponibilidade de drogas nas unidades)

☐ Tratamento prolongado

☐ Escassez de novas drogas

☐ Outro:

10. **Já ouviu falar em terapia com bacteriófagos para o tratamento de infecções bacterianas?**

☐ SIM ☐ NÃO

11. **Baseado em sua experiencia clínica, terapias alternativas ao uso de antibióticos seriam importantes?**

☐ SIM ☐ NÃO

12. **Caso houvesse indicação clínica, você faria o uso de bacteriófagos para tratar infecções bacterianas?**

☐ SIM ☐ NÃO

13. **Na sua opinião, os bacteriófagos se enquadrariam como opção terapêutica em quais das seguintes situações clínicas? (Aceita mais de 1 resposta)**

☐ Infecções de próteses e órteses

☐ Infecções causadas por microrganismos formadores de biofilme

☐ Infecção de Corrente Sanguínea

☐ Infecção do Trato Urinário

☐ Infecção de pele

☐ Descolonização de microrganismos multirresistentes

☐ Infecção do pé diabético

☐ Todas

☐ Nenhuma dessas

☐ Outras: Quais?

14. **Na sua opinião, o que seria essencial para que o uso de bacteriófagos fosse empregado nas instituições no Brasil?**

☐ Mais evidências em estudos clínicos/pesquisas

☐ Recomendação do Ministério da saúde através de seus documentos (guidelines, manuais)

☐ Estrutura para produção de produtos à base de bacteriófagos no Brasil

☐ Incentivo financeiro para estabelecimento de novas terapias ao combate de infecções no Brasil

☐ Equipes multidisciplinares com experiencia clínica e laboratorial no tema proposto

15. **Numa escala de 0 a 10, o quanto você acha que opções como o uso de bacteriófagos poderiam ajudar no combate da Resistencia aos antimicrobianos?**

☐ 1

☐ 2

☐ 3

☐ 4

☐ 5

☐ 6

☐ 7

☐ 8

☐ 9

☐ 10
