## Supplemental Figure 1 for "Brazilian clinicians’ perspectives on bacteriophage therapy for bacterial infections: awareness, acceptance, and implementation requirements"

**Supplementary Figure S1.** Geographical distribution of clinicians participating in the survey across Brazil. The map shows the number of respondents from each Brazilian state according to their reported location of professional practice. A total of 319 clinicians from all five geographical regions of Brazil participated in the study.

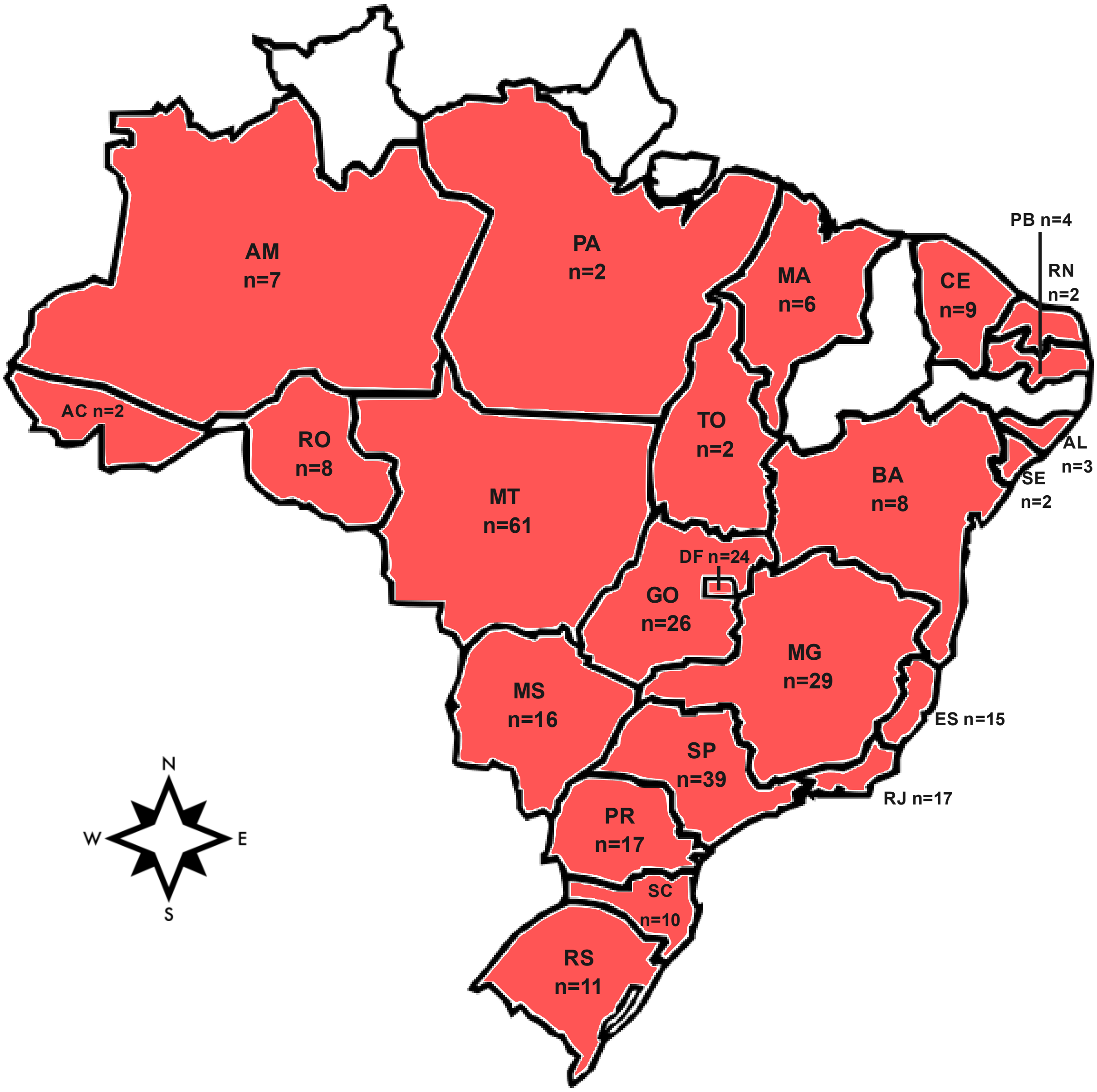
