## Supplemental Table 1 for "Brazilian clinicians’ perspectives on bacteriophage therapy for bacterial infections: awareness, acceptance, and implementation requirements"

**Supplementary Table S1. Factors perceived by clinicians as compromising successful treatment of bacterial infections (n = 167).**

| **Factor** | **n** | **%** |
| --- | --- | --- |
| Bacterial resistance | 155 | 92.8 |
| Prolonged treatment | 37 | 22.2 |
| Scarcity of new antimicrobial drugs | 31 | 18.6 |
| Limited therapeutic options (unavailability of drugs in healthcare facilities) | 28 | 16.8 |
| Other | 1 | 0.6 |

** Analysis was restricted to clinicians who reported previous awareness of bacteriophage therapy. Participants could select more than one factor; therefore, percentages do not total 100%.*

*† “Other” represents one free-text response referring to prolonged and ineffective treatment as contributing to bacterial resistance.*
